# The impact of maternal gestational diabetes on neonatal outcomes in Western Australia: a 5-year retrospective observational study

**DOI:** 10.64898/2026.12.13.26370377

**Authors:** Cheryl Anne Mackay, Michelle Bridget Hobday, Julie Hibbert, Elizabeth Anne Nathan, Jane-Anne Louise Gardner, Marina Mickleson, Dorothy Faye Graham, Scott White, Zoe Bradfield

## Abstract

**Introduction:** Gestational Diabetes Mellitus (GDM) is common and is associated with maternal and neonatal complications. However, neonatal outcomes data for Western Australia (WA) are limited.

**Methods:** A retrospective study was conducted at the Women and Newborn Health Service, WA from July 2019 to June 2024. Maternal and neonatal characteristics, and neonatal outcomes, were collected from perinatal records. Outcomes and associations with maternal GDM status were analysed using logistic or linear regression, and adjusted for gestational age, sex, year of birth and birth weight. Data were analysed in Stata version 19. Ethics approval was obtained.

**Results:** A greater proportion of GDM-positive (GDM-p) than GDM-negative (GDM-n) neonates required admission (26.2% vs 18.7%, *p*<0.001). Of the 6,577 admitted neonates forming the cohort, 1,577 were GDM-p and 5,000 (75%) GDM-n. GDM-p was associated with maternal age ≥40 years, higher BMI, parity ≥2, non-Caucasian ethnicity, lowest socioeconomic tertile, induction of labour, caesarean section and LGA. Fewer GDM-p neonates were ≥39 weeks’ (16.4% vs 38.4%, *p*<0.001). There was increased hypoglycaemia (AOR 1.83; 95% CI 1.63-2.06), TTN (AOR 1.26; 95% CI 1.03 – 1.53), HMD (COR 1.33; 95% CI 1.10 – 1.60) and composite of HMD, TTN and respiratory distress unspecified in the unadjusted analysis (COR 1.62; 95% CI 1.27 – 2.08) in GDM-p neonates. Factors associated with adverse neonatal outcomes included LGA (AOR 1.51; 95% CI 1.15-1.98), Indian ethnicity (AOR 1.47; 95% CI 1.04-2.09), and maternal BMI > 30kg/m^2^ (AOR 1.38; 95% CI 1.06-1.79).

**Conclusions:** Several maternal characteristics and neonatal outcomes are reported in association with GDM. Maternal obesity, ethnicity and LGA were associated with adverse neonatal outcomes.

## Introduction

Gestational Diabetes Mellitus (GDM) is a common medical condition affecting pregnant women, with recent prevalence estimates of 14% pregnancies impacted worldwide (1). However, prevalence varies greatly between regions ranging from 7.1% in North America and the Caribbean to 27.6% in the Middle East and North Africa (1). This is likely due to different approaches to screening and diagnosis but also to differences in the underlying population and socio-cultural risk factors (1). In Australia, GDM is the fastest growing type of diabetes with diagnosis doubling in the last decade and now estimated at ∼18% (2). National data indicate higher prevalence of GDM in some ethnic groups such as Asian, Indian, Aboriginal and Torres Strait Islander populations, mothers with a history of metabolic disorders, raised BMI and previous births with macrosomia (2).

GDM is also associated with significant short- and long-term complications for both mothers and their babies (1, 3, 4). Higher caesarean section and induction of labour rates, hypertensive disorders, risk of bleeding and third- and fourth-degree perineal tears are reported in mothers with GDM, and increased need for nursery admission, perinatal mortality, large for gestational age (LGA), birth trauma, hypoglycaemia, jaundice and respiratory distress, amongst other neonatal morbidities, are reported in their babies (1, 3). In the longer term, GDM is associated with cardio-metabolic risks in mother and baby including type 2 diabetes, excess adiposity and metabolic syndrome (5). Earlier diagnosis of maternal GDM (<26 weeks) has also been associated with adverse neurodevelopmental outcomes in children, including attention deficit hyperactivity disorder and autism spectrum disorder (5).

Despite the significant burden of disease from GDM, its well-described impact on both short- and long-term health outcomes for mothers and their babies, and the known regional variation in prevalence and severity, neonatal outcomes data specific to Western Australia is limited. Published literature largely predates the introduction of currently recommended screening and diagnostic guidelines and is based on large population and data linkage studies with limited neonatal outcomes reported (6, 7). There is also limited data related to factors associated with adverse neonatal outcomes in those born to mothers with GDM.

The Sweet Mum + Baby study therefore aimed to explore the experiences and outcomes of women living with GDM and their neonates in metropolitan Western Australia. The study aims to compare short term outcomes of neonates admitted to the neonatal unit at King Edward Memorial Hospital (KEMH) born to mothers living with and without maternal GDM and identify factors associated with adverse neonatal outcome.

## Methods

### Study design

A retrospective cross-sectional study was conducted. Routinely reported data was extracted from perinatal records of women and their babies who accessed the Women and Newborn Health Service (WNHS) in Western Australia over a 5-year period. The study is reported according to the Strengthening the Reporting of Observational Studies in Epidemiology (STROBE) guidelines (8). Ethics approval for the project was obtained from the Child and Adolescent Health Service Human Research Ethics Committee (RGS0000007197).

### Study setting and population

The study included neonates born at WNHS in Perth, the largest maternity service in Western Australia including a tertiary hospital (KEMH), a secondary hospital (Osborne Park Hospital), a freestanding birth centre (Family Birth Centre) and a publicly funded homebirth program (Community Midwifery Program). There are approximately 8,000 births across these services annually. At WNHS, all women, regardless of risk profile, are offered screening with an OGTT between 24- and 28-weeks’ gestation unless they decline, have already been diagnosed with gestational or pregestational diabetes, or have undergone bariatric surgery within the last 2 years (9). Those identified as at risk of GDM are offered screening in early pregnancy (10). All neonates born at WNHS who required intensive or special care during the study period were admitted to the neonatal unit at KEMH. The 92-bed neonatal unit at KEMH is the sole tertiary perinatal centre for the state and admits over 2,000 neonates annually.

All singleton neonates born at or after 29 weeks’ gestation who were born to women who received care and birthed at WNHS, and who were admitted to the neonatal unit at KEMH from 1 July 2019 to 30 June 2024, were included in the study. Neonates born before 29 weeks’ gestation were excluded as not all women would have been offered an OGTT by this time. Neonates born to women with preexisting diabetes (early diagnosed or type 1 and type 2) or overt diabetes in pregnancy, and multiple births were also excluded. Additionally, neonates with transient neonatal unit observation (< 4 hours) who were not admitted to the neonatal unit were excluded from the final analysis; 169 records (2.5%) of the 6,746 records of singleton neonates leaving a total n=6577.

### Data sources

Data was extracted from two databases: Stork, that collects data on pregnancy, birth and the postnatal period for the woman and baby, and Neobase, that collects data on neonates that are admitted to the neonatal unit at KEMH.

Data from the mother/baby dyad was extracted including maternal, neonatal and birth characteristics, and neonatal outcomes. Neonatal outcomes previously shown to occur more commonly in infants of mothers living with diabetes were included, namely hypoglycaemia, birth injury, hyaline membrane disease (HMD), transient tachypnoea of the newborn (TTN), respiratory distress of unspecified cause, meconium aspiration syndrome (MAS) and a composite of HMD, TTN and respiratory distress of unspecified cause, hypoxic ischaemic encephalopathy (HIE), sepsis and jaundice (10–15).

Area-level socioeconomic status was assessed using the Australian Bureau of Statistics Socio-Economic Indexes for Areas (SEIFA), which ranks geographical areas according to advantage or disadvantage. SEIFA scores were categorised into tertiles, representing low, middle and high socioeconomic status.

### Definition of study variables and outcomes

Study variables and outcomes were defined according to the Australia and New Zealand Neonatal Network (ANZNN) guidelines unless otherwise stated (16).

i. GDM is defined as glucose intolerance with onset or first recognition during pregnancy (17). Australian Diabetes in Pregnancy Society (ADIPS) diagnostic criteria for GDM are based on an OGTT with consumption of 75g of glucose performed between 24- and 28-weeks’ gestation, unless indicated earlier. Blood glucose levels were tested before consumption (fasting), and one and two hours after consumption, and GDM was diagnosed if the results were ≥5.1mmol/L, ≥ 10.0mmol/L and ≥8.5 mmol/L respectively as per the ADIPS diagnostic criteria at the time (18).
ii. Gestational age was assessed on maternal history and obstetric ultrasound at <20 weeks’ gestation or, in the absence of these, by clinical assessment as per the Dubowitz and Ballard score (19).
iii. Size for gestational age was considered small if a neonate’s weight plotted <10^th^ percentile, and large if it plotted >90^th^ percentile, for gestational age and sex (20).
iv. Hypoglycaemia was defined as a plasma glucose level (PGL) <2.6mmol/L (21).
v. HMD was defined as increasing respiratory distress or oxygen requirements, or need for ventilator support from the first six hours of life with a chest x-ray showing generalised reticulo-granular pattern, with or without air bronchograms.
vi. TTN was defined as respiratory distress with a chest x-ray showing increased lung markings, opacification of the transverse fissure and/or non-specific findings.
vii. Meconium aspiration was defined as respiratory distress presenting from immediately after birth to twelve hours of age with a chest x-ray showing over-expansion of the lungs with widespread coarse, fluffy infiltrates in neonates who require respiratory support for > 24 hours.
viii. Respiratory distress of unspecified cause included any non-specific respiratory distress in term or preterm babies requiring respiratory support.
ix. HIE was defined as a clinical syndrome of disturbed neurological function in a baby with difficulty initiating and maintaining respiration, depression of tone and reflexes, subnormal level of consciousness and often with seizures. Only neonates with HIE severe enough to require therapeutic hypothermia were included.
x. Birth injury included fractures, lacerations, Erb’s palsy and subgaleal haemorrhage.
xi. Neonatal sepsis was defined by positive blood or cerebrospinal fluid culture with a bacterial or fungal pathogen AND antibiotic treatment for ≥5 days. Early-onset sepsis (EOS) was defined as sepsis occurring at <48 hours of life and late-onset sepsis (LOS) as that occurring ≥48 hours after birth.

All respiratory diagnoses included only those requiring breathing support.

### Statistical analysis

Data were processed and analysed in Stata version 19 (22).

Continuous data were presented as means and standard deviations (SD) or medians and interquartile ranges (IQR) and compared between neonates born to GDM positive (GDM-p) women and those born to GDM negative (GDM-n) women using independent t-tests or Mann–Whitney U tests for parametric and nonparametric data respectively. Categorical data were summarised as frequencies and percentages and analysed using Chi-square tests.

Neonatal outcomes and associations with maternal GDM status were analysed using logistic or linear regression, and adjusted for gestational age (GA) at birth in weeks, neonate sex, year of birth and birth weight z-score. Subgroup analysis of neonates ≥36 weeks’ gestation was conducted as these neonates are typically at lower risk of admission to the nursery and may be disproportionately affected by GDM.

Adverse neonatal outcomes and associations with maternal and neonatal characteristics including type of maternal GDM management (medication (GDM-m) compared with diet (GDM-d), body mass index (BMI), ethnicity, socioeconomic status socio-economic indexes for areas (SEIFA) scores), and LGA in the neonate, were analysed within the subgroup of GDM-p women using logistic regression. These characteristics were chosen as they represent clinical characteristics, readily available at or before birth, that are thought to be associated with GDM. Crude (COR) and adjusted (AOR) odds ratios or mean difference estimates and their 95% confidence intervals (CI) were reported. All tests were two-sided and p-values <0.05 were considered statistically significant.

## Results

### Description of cohort

Between 1 July 2019 and 30 June 2024, there were 32,813 singleton livebirths at WNHS at or after 29 weeks’ gestation. Of the 32,813 livebirths, 6,022 (18.4%) were born to GDM-p and 26,791 (81.6%) to GDM-n women. There were 6,577 (20.0%) admissions to the neonatal unit during this time. A significantly higher proportion of neonates admitted were born to GDM-p ( 1,577, 26.2%) compared to GDM-n ( 5,000, 18.7%) women (*p*<0.001) with a crude odds ratio (COR) for admission of 1.54 (95% confidence interval (CI) 1.45-1.65).

There were 6,577 infants in the cohort for analysis (consort diagram in Figure 1). There were 1,577 GDM-p neonates, of which 808 (51.2%) were managed with medication (GDM-m) and 769 (48.8%) were managed with diet (GDM-d), and 5,000 (75%) neonates born to GDM-n women. Higher proportions of neonates born to GDM-p women had mothers who were 40 years and older (8.4% vs 4.4%, *p*<0.001), had a higher BMI at booking (median=29.1kg/m^2^ vs 24.9 kg/m^2^, *p*<0.001), had higher parity of ≥2 births (29.1% vs 23.7%, *p*<0.001), were non-Caucasian (53.9% vs 38.6%, *p*<0.001), lived in a postcode of lower socioeconomic status (30.6% vs 26.3% in the lowest tertile, *p*<0.001), underwent induction of labour (40.2% vs 34.1%, *p*<0.001) and gave birth by caesarean section (57.3% vs 46.1%, *p*<0.001). There were more babies born at 37- and 38-weeks’ gestation (46.8% vs 27%, *p*<0.001) and fewer babies born ≥39 weeks’ (16.4% vs 38.4%, *p*<0.001) in the GDM-p group compared with the GDM-n group. There was no significant difference in median birth weights between the two groups, but there were more LGA neonates (282, 17.9% vs 538, 11.0%, *p*<0.001) and higher birth weight z-scores (median = 0.08 vs -0.11, *p*<0.001) in neonates born to GDM-p compared to GDM-n women. Maternal and neonatal characteristics are presented in Table 1.

**Figure 1:**
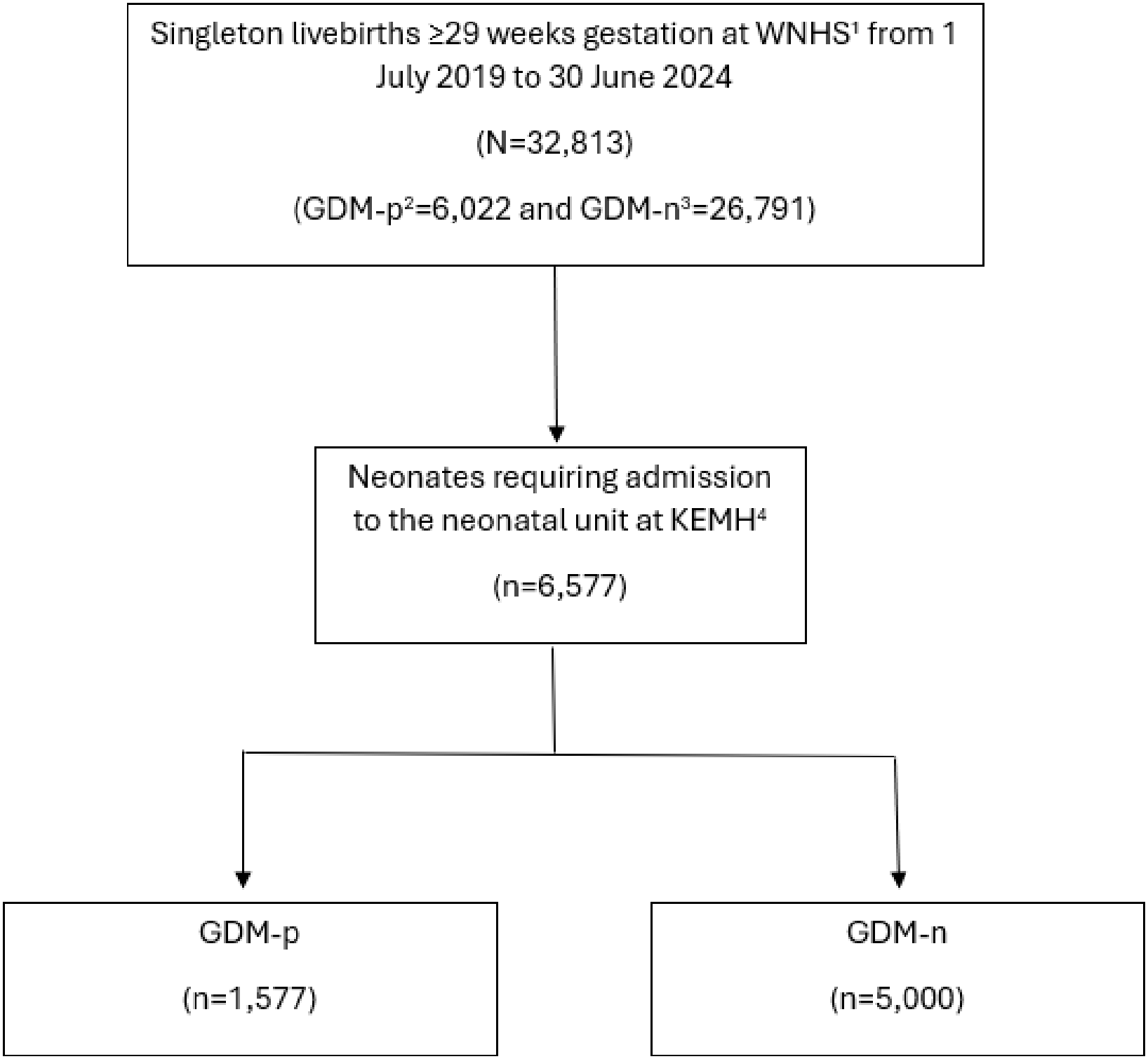
Flow chart of case inclusion. ^1^WNHS: Women and Newborn Health Service; ^2^GDM-p: Gestational Diabetes Mellitus – positive; ^3^GDM-n: Gestational Diabetes Mellitus – negative; ^4^KEMH: King Edward Memorial Hospital.

**Table 1:** Maternal and neonatal characteristics of the study cohort by maternal GDM^1^ status (n=6,577)

|  | **GDM-negative<br>(n=5,000)** | **GDM-positive<br>(n=1,577)** | ***p*-value** |
|---|---|---|---|
| ***Maternal characteristics*** |  |  |  |
| *Age (years)* |  |  |  |
| Median (IQR) | 31 (26-34) | 32 (29-36) | <0.001 |
| ≥40 years (n, %) | 218 (4.4) | 132 (8.4) | <0.001 |
| *BMI at booking [*Median (IQR)] | 24.9 (21.9-29.4) | 29.1 (24.5-35.9) | <0.001 |
| *Parity (n, %)* |  |  |  |
| <2 | 3,815 (76.3) | 1,119 (70.9) | <0.001 |
| ≥2 | 1,185 (23.7) | 458 (29.1) |  |
| *Maternal ethnicity (n, %)* |  |  |  |
| Caucasian | 3,068 (61.4) | 727 (46.1) | <0.001 |
| Aboriginal | 587 (11.7) | 174 (11.0) |  |
| Asian | 449 (9.0) | 237 (15.0) |  |
| Indian | 241 (4.8) | 174 (11.0) |  |
| Other<sup>2</sup> | 655 (13.1) | 265 (16.8) |  |
| *Socioeconomic status<sup>3</sup> (n%)* |  |  |  |
| 1 (lowest) | 1,317 (26.3) | 482 (30.6) | <0.001 |
| 2 | 1,447 (28.9) | 522 (33.1) |  |
| 3 (highest) | 2,236 (44.7) | 573 (36.3) |  |
| ***Neonatal characteristics*** |  |  |  |
| *Sex (n, %)* |  |  |  |
| Female | 2,232 (44.6) | 652 (41.3) | 0.06 |
| Male | 2,767 (55.3) | 925 (58.7) |  |
| Indetermined | 1 (0.01) | 0 |  |
| *Birth weight* |  |  |  |
| Median weight (g) (IQR) | 3,050 (2,320-3,570) | 3,052 (2,350-3,560) | 0.723 |
| Z-score [Median (IQR)] | -0.11 (-0.9-0.62) | 0.08 (-0.76-0.91) | <0.001 |
| Weight for age (n, %) |  |  |  |
| AGA<sup>4</sup> | 3,685 (73.7) | 1,083 (68.7) | <0.001 |
| SGA<sup>5</sup> | 766 (15.3) | 212 (13.4) |  |
| LGA<sup>6</sup> | 548 (11.0) | 282 (17.9) |  |
| Indetermined | 1 (0.00) | 0 |  |
| *Gestational age (n, %)* |  |  |  |
| 29-31 weeks | 315 (6.3) | 99 (6.3) | <0.001 |
| 32 to 35 | 992 (19.8) | 341 (21.6) |  |
| 36 weeks | 422 (8.4) | 141 (8.9) |  |
| 37 weeks | 633 (12.7) | 292 (18.5) |  |
| 38 weeks | 713 (14.3) | 447 (28.3) |  |
| 39 weeks | 866 (17.3) | 186 (11.8) |  |
| 40 weeks | 657 (13.1) | 56 (3.6) |  |
| 41+ weeks | 402 (8.0) | 15 (0.95) |  |
| *5-minute Apgar (n, %)* |  |  |  |
| <7 | 369 / 4,986 (7.4) | 109 / 1,575 (6.9) | 0.523 |
| ≥7 | 4,617 / 4,986 (92.6) | 1,466 / 1,575 (93.1) |  |
| *Onset of labour (n %)* |  |  |  |
| Induction | 1,706 (34.1) | 634 (40.2) | <0.001 |
| Spontaneous | 1,963 (39.3) | 359 (22.8) |  |
| No labour | 1,331 (26.6) | 584 (37.0) |  |
| *Method of birth (n, %)* |  |  |  |
| Vaginal |  |  | <0.001 |
| Spontaneous | 2,011 (40.2) | 507 (32.1) |  |
| Assisted | 682 (13.6) | 166 (10.5) |  |
| Caesarean section | 2,307 (46.1) | 904 (57.3) |  |

GDM<sup>1</sup>: Gestational Diabetes Mellitus; Other<sup>2</sup>: Māori, Polynesian, African and unknown; Socioeconomic status<sup>3</sup> in tertiles; AGA<sup>4</sup>: Appropriate for gestational age; SGA<sup>5</sup>: Small-for-gestational-age; LGA<sup>6</sup>: Large-for-gestational age.

### Neonatal outcomes

A significantly greater proportion of neonates born to GDM-p compared to GDM-n women developed hypoglycaemia (AOR 1.83; 95% CI 1.63-2.06) and had TTN (AOR 1.26; 95% CI 1.03 – 1.53) (Table 2). Neonates born to GDM-p women were also disproportionately affected by HMD (COR 1.33; 95% CI 1.10 – 1.60) and the composite outcome of HMD, TTN and respiratory distress of unspecified cause (COR 1.62; 95% CI 1.27 – 2.08); however, the latter differences were not significant in the adjusted models (Table 2). There were no other significant differences in outcomes in neonates born to GDM-p and GDM-n mothers.

**Table 2:** Neonatal outcomes by maternal GDM^1^ status of the study cohort (n = 6,577)

| **Neonatal Outcomes**<br>□ | **GDM-negative<br>n (%)** | **GDM-positive<br>n (%)** | ***p*-value** | **Odds ratio** |  |
|  |  |  |  | **COR<sup>2</sup> (95% CI)** | **AOR<sup>3</sup> (95%CI** |
|---|---|---|---|---|---|
| **Hypoglycaemia** | 1,531 (30.6) | 725 (46.0) | <0.001 | 1.93 (1.72-2.16) | 1.83 (1.63-2.06) |
| **HIE<sup>4</sup>** | 39 (0.78) | 14 (0.89) | 0.676 | 1.23 (0.65-2.34) | 1.56 (0.80-3.05) |
| **Birth injury<sup>5</sup>** | 342 (6.8) | 86 (5.5) | 0.052 | 0.79 (0.62-1.00) | 0.88(0.68-1.13) |
| **Jaundice<sup>6</sup>** | 1,236 (24.7) | 413 (26.2) | 0.240 | 1.08 (0.95-1.23) | 0.90 (0.77-1.05) |
| **Respiratory** |  |  |  |  |  |
| MAS<sup>7</sup> | 140 (2.8) | 18 (1.1) | <0.001 | 0.43 (0.25-0.73) | 0.90 (0.51-1.59) |
| HMD<sup>8</sup> | 678 (13.6) | 240 (15.2) | 0.097 | 1.33 (1.10-1.60) | 1.23 (0.94-1.60) |
| TTN<sup>9</sup> | 1,418 (28.4) | 456 (28.9) | 0.670 | 1.03 (0.86-1.24) | 1.26 (1.03-1.53) |
| Respiratory distress unspecified | 221 (4.4) | 61 (3.9) | 0.346 | 0.97 (0.68-1.38) | 1.07 (0.74-1.55) |
| Composite (HMD, TTN, unspecified) | 2,300 (46.0) | 752 (47.7) | 0.242 | 1.62 (1.27-2.08) | 1.27 (0.98-1.65) |
| **Neonatal sepsis** | 21 (0.42) | 7 (0.44) | 0.899 | 1.28 (0.50-3.28) | 1.26 (0.49-3.27) |
| **Neonatal death** | 19 (0.38) | 5 (0.32) | 0.718 | 0.89 (0.33-2.41) | 0.77 (0.28-2.08) |

GDM<sup>1</sup>: Gestational diabetes mellitus; COR**<sup>2</sup>:** Crude odds ratio (reference group GDM-n); AOR<sup>3</sup>: Adjusted odds ratio (reference group GDM-n) adjusting for sex, year of birth, gestational age and birth weight z-score; HIE<sup>4</sup>: Hypoxic ischaemic encephalopathy; Birth injury<sup>5</sup>: Extensive bruising, bone fractures, Erb’s palsy, subgaleal haemorrhage and birth injury unspecified; Jaundice<sup>6</sup>: Jaundice requiring special care nursery admission for phototherapy; MAS<sup>7</sup>: Meconium aspiration syndrome; HMD<sup>8</sup>: Hyaline membrane disease; TTN<sup>9</sup>: Transient tachypnoea of the newborn.

The sub-analysis models for neonates born at or beyond 36 weeks’ gestation are shown in Table 3. Among these infants, there was a significantly higher proportion admitted to the neonatal unit born to GDM-p (1,137/5,501, 20.7%) compared to GDM-n (3,693/25,211, 14.6%) women (p<0.001, COR 1.52, 95% CI 1.41-1.63). Mean birthweight z-score was increased (adjusted mean difference: 0.30; 95% CI 0.22-0.38) and the odds of being LGA was higher (AOR: 1.82; 95% CI 1.53-2.17) in neonates born to GDM-p compared to GDM-n women. There was a higher adjusted odds of hypoglycaemia (AOR: 1.96; 95% CI 1.69-2.26), HMD (AOR 1.49; 95% CI 1.03-2.16) and the respiratory composite of HMD, TTN and respiratory distress of unspecified cause (AOR: 1.41; 95% CI: 1.05-1.88) in those born to GDM-p women.

**Table 3:** Neonatal outcomes by maternal GDM^1^ status of the study cohort born at ≥ 36 weeks’ gestation (n=4,830)

| **Neonatal Outcomes**<br>□ | **GDM-negative<br>N=3,693** | **GDM-positive<br>N=1,137** | ***p*-value** | **Odds ratio** |  |
|  | **n (%)** | **n (%)** |  | **COR<sup>2</sup> (95% CI)** | **AOR<sup>3</sup> (95%CI)** |
|---|---|---|---|---|---|
| **LGA** | 448/3692 (12.1) | 228 (20.1) | <0.001 | 1.82 (1.52-2.17) | 1.82 (1.53-2.17) |
| **Hypoglycaemia** | 963 (26.1) | 520 (45.7) | <0.001 | 2.39 (2.08-2.74) | 1.96 (1.69-2.26) |
| **HIE<sup>5</sup>** | 35 (0.9) | 11 (1.0) | 0.952 | 1.02 (0.52-2.02) | 1.31 (0.63-2.70) |
| **Birth injury<sup>6</sup>** | 301 (8.2) | 77 (6.8) | 0.130 | 0.82 (0.63-1.06) | 1.00 (0.76-1.31) |
| **Jaundice<sup>7</sup>** | 418 (11.3) | 143 (12.6) | 0.247 | 1.13 (0.92-1.38) | 0.97 (0.79-1.20) |
| **Respiratory** |  |  |  |  |  |
| MAS<sup>8</sup> | 139 (3.8) | 17 (1.5) | <0.001 | 0.39 (0.23-0.65) | 0.78 (0.46-1.34) |
| HMD<sup>9</sup> | 83 (2.2) | 50 (4.4) | <0.001 | 2.00 (1.40-2.86) | 1.49 (1.03-2.16) |
| TTN<sup>10</sup> | 1219 (33.0) | 388 (34.1) | 0.485 | 1.05 (0.91-1.21) | 0.97 (0.84-1.12) |
| Respiratory distress unspecified | 186 (5.0) | 48 (4.2) | 0.263 | 0.83 (0.60-1.15) | 0.77 (0.55-1.08) |
| Composite (HMD, TTN, unspecified) | 1474 (39.9) | 482 (42.4) | 0.137 | 1.68 (1.27-2.22) | 1.41 (1.05-1.88) |
| **Neonatal death** | 12 (0.3) | 0 (0.0) | 0.081 | Not estimable | Not estimable |

GDM<sup>1</sup>: Gestational diabetes mellitus; COR**<sup>2</sup>:** Crude odds ratio (reference group GDM-n); AOR<sup>3</sup>: Adjusted odds ratio (reference group GDM-n) adjusting for sex, year of birth, gestational age and birth weight z-score; LGA<sup>4</sup>: Large for gestational age; HIE<sup>5</sup>: Hypoxic ischaemic encephalopathy; Birth injury<sup>6</sup>: Extensive bruising, bone fractures, Erb’s palsy, subgaleal haemorrhage and birth injury unspecified; Jaundice<sup>7</sup>: Jaundice requiring SCN admission for phototherapy; MAS<sup>8</sup>: Meconium aspiration syndrome; HMD<sup>9</sup>: Hyaline membrane disease; TTN<sup>10</sup>: Transient tachypnoea of the newborn.

### Associations with adverse neonatal outcomes in those born to GDM-p women

Among the cohort of 1,577 neonates born to GDM-p women, there were higher odds of neonatal hypoglycaemia among those born LGA (AOR 1.51; 95% CI 1.15-1.98), to women of Indian ethnicity (AOR 1.47; 95% CI 1.04-2.09), and to women with BMI > 30kg/m^2^ at booking (AOR 1.38; 95% CI 1.06-1.79) (Table 4). The association with LGA remained significant among the subset of neonates born at or beyond 36 or more weeks’ gestational age (AOR 1.41; 95% CI 1.03-1.90). There were higher odds of respiratory distress unspecified among neonates born to women of Indian ethnicity (AOR: 3.54; 95% CI: 1.37-9.12).

**Table 4:** Associations between neonatal outcomes and fetal and maternal characteristics in the cohort of neonates born to GDM-positive women (n = 1,577)

|  | **Ethnicity<sup>1</sup>** |  |  | **Maternal age ≥40 years<sup>2</sup> (n=132)** | **Maternal BMI >30kg/m<sup>2</sup> (n=713)<sup>3</sup>** | **Lowest SEIFA tertile<sup>4</sup> (n=482)** | **GDM-m<sup>5</sup> (n=808)** | **LGA<sup>6</sup> (n=282)** |
|  | **Aboriginal or TSI<sup>7</sup> (n=174)** | **Asian (n=237)** | **Indian (n=174)** |  |  |  |  |  |
|  | AOR<sup>8</sup><br>(95% CI) | AOR<br>(95% CI) | AOR<br>(95% CI) | AOR<br>(95% CI) | AOR<br>(95% CI) | AOR<br>(95% CI) | AOR<br>(95% CI) | AOR<br>(95% CI) |
|---|---|---|---|---|---|---|---|---|
| **Hypoglycaemia** | 0.84(0.60-1.18) | 0.83(0.61-1.13) | 1.47(1.04-2.09) | 0.88(0.6-1.24) | 1.38(1.06-1.79) | 1.17(0.9-1.52) | 1.03(0.83-1.26) | 1.51(1.15-1.98) |
| **HMD<sup>9</sup>** | 0.83(0.42-1.63) | 0.43(0.21-0.88) | 0.73(0.33-1.62) | 1.09(0.52-2.3) | 1.03(0.59-1.79) | 0.85(0.49-1.48) | 1.08(0.69-1.69) | 0.88(0.49-1.59) |
| **TTN<sup>10</sup>** | 1.20(0.69-2.08) | 0.79(0.45-1.40) | 0.62(0.32-1.17) | 1.52(0.82-2.81) | 1.14(0.72-1.79) | 0.96(0.61-1.51) | 0.94(0.65-1.36) | 1.40(0.88-2.24) |
| **Respiratory distress (unspecified)** | 0.95(0.30-2.99) | 2.14(0.82-5.61) | 3.54(1.37-9.12) | 0.61(0.17-2.13) | 0.79(0.35-1.76) | 2.11(0.91-4.89) | 1.66(0.83-3.32) | 0.80(0.31-2.04) |
| **Composite (HMD, TTN, respiratory distress unspecified)** | 0.83(0.42-1.63) | 0.43(0.21-0.88) | 0.73(0.33-1.62) | 1.14(0.61-2.13) | 0.91(0.57-1.43) | 0.89(0.56-1.42) | 1.19(0.82-1.73) | 1.09(0.66-1.79) |

<sup>1</sup>Reference group: Caucasian, <sup>2</sup>Reference group: Maternal age <40 years, <sup>3</sup>Reference group: Low / normal BMI, <sup>4</sup>Socio-economic indices for areas and reference group the highest SEIFA tertile, <sup>5</sup>GDM-m: GDM managed with medication and reference group GDM managed with diet; <sup>6</sup>LGA: large for gestational age and reference group appropriate size for gestational age neonates, <sup>7</sup>Torres Strait Islander, <sup>8</sup>Adjusted odds ratio (adjusted for gestational age, sex, birth weight z-score and year of birth), <sup>9</sup>Hyaline membrane disease, <sup>10</sup>Transient tachypnoea of the newborn.

## Discussion

In this 5-year, retrospective cohort study we report several well described maternal and neonatal associations with GDM and identify neonates born to GDM-p women who are at higher risk of adverse outcomes. Specifically, we report increased hypoglycaemia and respiratory conditions in neonates who are LGA and/or born to GDM-p women with BMI > 30kg/m^2^ at booking? and Indian ethnicity.

Several known maternal characteristics and neonatal complications associated with GDM were identified in this study. Maternal characteristics included advanced maternal age, higher BMI, higher parity, non-Caucasian ethnicity and lower socioeconomic group. These characteristics were not unexpected and mirror findings from previous research, including previous Western Australian and international data (6, 23, 24). Neonatal complications included LGA and higher birth weight z-scores, increased risk of nursery admission, hypoglycaemia and respiratory morbidities, including in neonates ≥36 weeks’ gestation who are expected to have a more straightforward course and be less likely to need nursery admission. These neonatal complications have been described previously, but data from Western Australia to date has been limited to population-based data with significantly less detail (7, 25). It is evident that neonatal complications of GDM remain a challenge despite the adoption of current screening, diagnostic and treatment guidelines. Our data confirm that we can increasingly identify populations with higher risk during pregnancy, and those whose neonates are more likely to require neonatal unit admission. Research must now move beyond describing these patterns to co-designing and testing targeted interventions with priority populations that can meaningfully change outcomes.

There were also certain expected neonatal outcomes associated with maternal GDM that we didn’t find. No significant differences were observed in jaundice requiring neonatal unit admission, HIE or birth injury, despite previously reported associations with GDM (24). These findings require cautious interpretation because less severe jaundice managed outside the neonatal unit was not captured, HIE and birth injury were uncommon, and this observational analysis cannot determine whether differences in timing or mode of birth influenced the results. Adequately powered prospective studies are needed to determine whether contemporary GDM management prevents rarer complications or changes the pattern of neonatal morbidity.

The higher numbers of births at 37- and 38-weeks’ gestation in our cohort is consistent with findings elsewhere in the literature and reflects the common practice of iatrogenic delivery at late preterm and early term gestations in women with GDM (25, 26). Earlier birth is thought to reduce the risk of fetal demise, fetal overgrowth, and birth injury, particularly where blood glucose levels are not in target range (25). However, this is not supported by good evidence and should be carefully balanced with the increased neonatal morbidity associated with late preterm and early term birth (25). A recent large, population-based study from Canada shows that iatrogenic delivery at 36 and 37 weeks’ gestation in women with GDM is associated with increased risk of neonatal morbidity and mortality compared with expectant management, affecting 76.7 and 27.8 excess cases per 1000 deliveries respectively (26). The risk benefit ratio shifts significantly by 38-, 39- and 40-weeks’ gestation such that the risk of neonatal morbidity/mortality is lower, affecting 7.9, 27.3 and 15.9 fewer cases per 1000 deliveries respectively (26). In addition, although the relative risk of stillbirth is increased for women with GDM, the absolute risk remains low, translating to a large number of women undergoing earlier delivery (4400, 1500 and 1300 at 38, 39 and 40 weeks’ gestation respectively) to prevent one stillbirth (27). Although some women and clinicians may choose the risks associated with induction of labour over that of perinatal death, a pragmatic approach would be to consider iatrogenic delivery at or close to 40 weeks’ gestation unless other specific indications, for example poor glycaemic control, are present.

Maternal BMI >30kg/m^2^, Indian ethnicity and LGA were associated with increased risk of neonatal hypoglycaemia and respiratory distress however, Aboriginal ethnicity was not. Previous findings from Western Australia show that diabetes in pregnancy increased the risk of adverse outcomes to a greater extent in Aboriginal compared with non-Aboriginal women (6). However, pregestational diabetes was included in this previous analysis and not in ours, which is likely to have impacted the findings. The associations between high maternal BMI, Indian ethnicity and LGA with adverse neonatal outcomes enables identification of neonates at risk and supports appropriate clinical decision making and management of patients.

Several other studies report predictors of adverse outcomes in neonates born to GDM-p women including maternal age, family history of diabetes, multiparity, elevated BMI, and results of the 3-hour OGTT (28–31). However, the pool of research related to risk stratification is small and limited to single-centre and/or retrospective studies with small sample size and not related to Western Australia. An ideal approach would be an integrated, multifactorial model to appreciate the relative weight of contribution and interconnectedness of individual predictive factors including BMI, ethnicity, maternal age, multiparity, OGTT results, glycaemic control, antihyperglycaemic medication, and LGA in the fetus or newborn. An example would be using neural network algorithms and machine learning, as done by Houri et al, based on a large dataset from multiple centres (30).

In this study, GDM was diagnosed on current guidelines recommending an OGTT at 24 – 28 weeks’ gestation. It should be noted that approximately 25 – 65% of cases of GDM can be diagnosed before 24 weeks’ (24). Earlier diagnosed GDM is associated with excessive fetal growth and adiposity as well as other obstetric and neonatal complications (24). In addition, earlier treatment has been shown to reduce excessive gestational weight gain, improve glycaemic control, reduce the composite of adverse neonatal outcomes including macrosomia, shoulder dystocia, respiratory distress and neonatal admission, and may also reduce maternal complications (32–34). Earlier and repeat investigation for GDM may be a consideration in the future but would likely require a diagnostic test less time consuming and more acceptable to pregnant women (35–37).

The study had several strengths, including the use of five years of routinely collected data from a large maternity and neonatal service, including a tertiary referral hospital. The study was further strengthened by linking two databases, one the perinatal dataset that included data from the woman’s booking through pregnancy and birth to the postnatal period, and the other including neonatal treatment and outcomes for neonates admitted to the special care nursery. Additionally, the data was analysed using robust statistical methodology. However, the study relied on routinely collected data which resulted in some clinical variables, such as HbA1C levels, which would have been useful in the analysis, not being available. It also relied on routine data collection which, although checked, may contain errors.

In conclusion, this study reported several well-described maternal characteristics and neonatal outcomes associated with GDM. It also found an association between maternal BMI > 30kg/m^2^ at booking, ethnicity and LGA with an increase in adverse neonatal outcomes and raised opportunities for future research, especially related to risk stratification for neonates born to GDM-p women ideally based on large, multicentre datasets.

## Data Availability

All data produced in the present study are available upon reasonable request to the authors

